# Are Post-COVID Conditions Equally Predictable? A Machine Learning Study Across Body Systems and Follow-up Periods

**DOI:** 10.64898/2026.12.22.26371143

**Authors:** Thanh T.D. Phan, Bari J Dzomba

## Abstract

Post-COVID conditions (PCCs) are heterogeneous and include a wide range of health problems, but prediction studies on specific PCC outcomes remain limited. We aimed to assess the predictability of specific PCCs across thirteen body systems and four follow-up periods after initial COVID-19 infection from 31 to 365 days, compare the composite ‘Any PCC’ outcome with specific outcomes, and examine important features by body system and period using SHapley Additive exPlanations (SHAP) analysis. We retrospectively analyzed 78,010 eligible patients in the Track PCC Temple EHR dataset between March 01, 2020, and January 31, 2025. Using machine learning approaches, composite Any PCC, congestive heart failure, kidney disease, type 2 diabetes, and cognitive disorders were more consistently predictable than other outcomes across periods. SHAP analysis identified age at initial COVID-19 diagnosis, pre-existing condition burden, and body-system-specific pre-existing conditions as important predictors, with variation across PCC outcomes and follow-up periods. Acute-phase clinical features were more prominent in the 31–90-day period, while insurance-related features were more prominent in later periods. Our findings may improve understanding of specific PCC predictability and support earlier identification, intervention, and personalized post-COVID care.

## 1. Introduction

In the early stages of the pandemic in April 2020, there were emerging reports from patients that previously healthy individuals were experiencing persistent symptoms and not fully recovering from SARS-CoV-2 infection [1]. This is known as LONG COVID or Post-COVID condition (PCC). PCC is not one condition; it can include a wide range of ongoing health problems, such as respiratory and heart, neurological, and digestive symptoms, as well as new or worsening health conditions, such as diabetes, heart conditions, blood clots, muscle weakness, etc. [2]. These signs, symptoms, and conditions can last weeks, months, or years after infection [3]. Studies have found that PCC has impacted millions of Americans across all age groups [4] and can limit their daily activities [5].

Despite the recognition of PCC as a critical public health concern, limited studies have focused on the predictability of specific PCC outcomes. For example, several studies [6–11] used machine learning models to predict conventional composite PCC, defined by one International Classification of Diseases, 10^th^ revision (ICD-10) code, U.099: Post COVID-19 condition, unspecified [12] introduced on October 1, 2021. Reliance solely on this code limits the ability to account for PCC cases occurring before its implementation, and does not allow for the prediction of specific PCC. Notably, to our knowledge, only one study to date by Zang et al. [13] has predicted specific PCC outcomes. However, their study only captured PCC diagnoses within 31 to 180 days after patients’ first COVID-19 infection date. This limitation is particularly important considering that patients may experience multiple COVID-19 infections and develop PCC over a longer follow-up period.

Our study aimed to address the above limitations, as predicting specific, condition-tailored PCCs rather than composite or unspecified cases could be more impactful and enhance clinical decision-making. Specifically, the study included four main objectives. (1) We developed machine learning pipelines to predict the risk of developing a wide range of specific PCC outcomes and to assess their predictability up to 365 days following patients’ initial COVID-19 diagnosis. (2) We further split the follow-up time into three consecutive periods to assess how the predictability of specific PCC outcomes changes over time. (3) We examine whether specific PCC outcomes are more predictable than the composite PCC outcome. Lastly, (4) we examined which predictors or features contribute most consistently across PCC outcomes as well as body systems and follow-up periods.

## 2. Method

### 2.1. Data Source

The parent project of this study is the Tracking Post-COVID Conditions (Track PCC)’s Passive Surveillance portion, in which Temple University is one of the 5 participating sites in a multi-site cooperative agreement [14]. Each site submitted its processed and transformed dataset from 03/01/2020 to the quarter cutoff date to the Centers for Disease Control and Prevention every quarter. The data used for this study is the Temple Track PCC Electronic Health Record (EHR) dataset, comprising data from 8 hospitals and healthcare centers of Temple University Health System in Philadelphia, Pennsylvania. The data were de-identified and aggregated by the parent project’s honest data broker. Specifically, the broker transformed all date-related variables into the number of days relative to each patient’s initial COVID-19 diagnosis date, with negative values representing dates before the diagnosis and positive values representing dates after. The broker also assigned each COVID-19 infection date to each corresponding COVID-19 pandemic wave (see the definitions below), calculated the total number of COVID-19 infections recorded for each patient across all data sources in the parent project, and removed all protected health information.

This dataset includes 109,972 individuals infected with COVID-19 from March 01, 2020 to January 31, 2025. Additionally, they are individuals residing in 24 ZIP codes in Philadelphia, based on patient addresses recorded closest to the date of their initial COVID-19 diagnosis.

### 2.2. Eligibility

Eligible individuals for this study include (1) adults who are aged 18 or older, and (2) having either at least one diagnosis code or a hospital admission from day 31 after the initial COVID-19 infection date, to ensure that they are connected to the healthcare network after being infected with COVID-19.

### 2.3. Outcome Labels

The parent study identified incident PCC outcomes from 31 to 365 days following the initial COVID-19 infection or through January 31, 2025, whichever came first. The study identified the new onset of 49 PCC outcomes using ICD-10-CM codes and dates of clinical diagnosis. PCC diagnoses documented after the acute infection period were compared with diagnoses before COVID-19 infection, and only new diagnoses not present before infection were considered incident PCC outcomes. Refer to the supplementary materials from Jones et al. [14] and Dixon et al. [15] for the full list of PCC definitions, pre-existing conditions, and corresponding ICD-10-CM codes.

The dataset included 49 binary PCC outcome labels across four post-acute periods following initial COVID-19: 31-90 days, 91-180 days, 181-365 days, and the aggregated 31-365-day period. Patients who were flagged with a PCC within a period would not be flagged with the same PCC within later period(s); the aggregated 31-365-day period summarizes all flagged PCC outcomes across the three component periods.

The PCC outcomes predefined by Track PCC project included autoimmune diseases, acute myocardial infarction, acute pulmonary embolism, cardiac dysrhythmias, cerebrovascular disease, circulatory signs and symptoms, coronary atherosclerosis and other heart disease, rheumatic heart disease, congestive heart failure, hypertension, myocarditis and cardiomyopathy, dermatologic conditions, type I diabetes, type 2 diabetes, other diabetes mellitus, digestive system disorders, esophageal disorders, coagulation and hemorrhagic disorders, phlebitis; thrombophlebitis and thromboembolism, liver disease, muscle disorders, musculoskeletal pain, not low back pain, myoneural disorders foreign body granulomas, anxiety disorders, ataxia/trouble walking, autonomic dysfunction, cognitive disorders encephalitis, headache, mood disorders, peripheral nerve disorders, seizures, sleep disorders, substance use disorders, cognition, perception, emotional state and behavior symptoms, mental health signs and symptoms, schizophrenia spectrum disorders, kidney disease, asthma, respiratory disease, not asthma, respiratory symptoms hearing loss and disturbances, smell and taste disturbances, visual disturbances, malaise and fatigue, nutritional deficiency, multisystem inflammatory syndrome, and PCC-defining condition encoded by ICD-10 code U.099. Additionally, in each of the four periods above, we added an extra label “Any PCC” to identify any PCC recorded for a patient: a patient has a value of 1 in a period if that patient has at least one condition among the 49 labels, and 0 otherwise. Detailed 50 PCC outcomes’ prevalence by period is reported in Supplementary Table S1.

### 2.4. Data Preprocessing

The study used a diverse set of features to train and test the machine-learning predictive models. The final dataset included 165 features grouped into five categories: demographic and social characteristics, clinical and health behavior characteristics, pre-COVID-19 clinical history, clinical characteristics during the acute infection phase, and vulnerability and geography indices. The full list of features is reported in Supplementary Table S2.

#### Demographic and social characteristics

Age at initial COVID-19 diagnosis, one-hot encoded sex, race, ethnicity, insurance, and homelessness. The one-hot encoded features included additional “Unknown” features when detailed data is not available in the source. Homeless indicates whether or not an individual was homeless at the initial COVID-19 infection.

#### Clinical and health behavior characteristics

Estimated Body Mass Index (BMI) and smoking status at initial COVID-19 diagnosis are one-hot encoded. The original BMI continuous value was converted to the CDC’s Adult BMI Categories [16]. Total COVID-19 vaccination doses before and after initial COVID-19 diagnosis were calculated. We also calculated the number of doses per vaccine manufacturer, with rare categories combined into the “Others” category.

#### Pre-COVID-19 clinical history

Comorbidity features included a numeric feature that counts the number of comorbidities a patient had before their initial COVID-19 diagnosis, and 20 different one-hot-encoded features representing 20 comorbidity groups defined in the parent study protocol. Immunosuppressive medication (e.g., Prednisone, Dexamethasone, etc.) ordered within 180 days before the date of initial COVID-19 diagnosis was one-hot encoded, with drugs with fewer than 50 records grouped under “Others”. We also calculated the total number of admissions over the three years preceding the initial COVID diagnosis by admission type.

#### Clinical characteristics during acute infection phase

For each COVID-19 infection, we extracted admission type and severity-related information from the hospitalizations that occurred during the acute phase. These variables were then one-hot encoded. Admission types with fewer than 50 records were removed, and a binary feature, “Any hospital admission”, indicating whether a patient had any admission type, was added to partly retain the removed data. Similar processing was applied to severity-related features.

We calculated the total number of hospitalizations a patient experienced during each acute infection phase. COVID-19 medications (e.g., Remdesivir, Paxlovid, etc.) ordered during each acute infection phase were one-hot encoded. Rare medications having fewer than 50 records were removed, and an “Any COVID-19 medication” feature was added to capture partly removed data.

We counted new infections (defined as those occurring more than 90 days after the previous infection in the Track PCC protocol) per patient across different COVID-19 waves. To define COVID-19 waves, we reused the definition of index periods in Zang et al [13] from March 2020 to November 2021, and added additional waves from December 2021 to January 2025 using information from the CDC [16,17].

Days from infection 2 to 1, infection 3 to 1, and infection 4 to 1 are features that capture the number of days from the date of the initial COVID diagnosis to the subsequent infection dates. Four binary variables summarize whether a patient had infection 1 to 4 (patients in our data cohort had up to 4 infections).

#### Vulnerability & Geography Indices

This category includes vulnerability indices and other key geographical descriptors of the census tract area where an individual resided at the initial COVID-19 diagnosis. Missing records were replaced with the median value of the corresponding feature. Since the entire Temple dataset collected only the Philadelphia County population, county-level indices with a single unique value were removed because they cannot help machine learning models distinguish patients in our cohort.

### 2.5. Eligible PCC Outcomes

We split the dataset into four follow-up periods and retained only patients who have reached the maximum number of observed days in each period (e.g., all patients in the 91-180-day dataset must have been observed for a full 90 days). This strategy was implemented to avoid bias in model evaluation. For example, a model may correctly predict that a patient would develop a PCC during the observation period, but the patient may be labeled as non-PCC simply because follow-up ended before the condition could be observed, resulting in a biased false-positive evaluation.

For each period, we summarized the total number of positive samples for each PCC. We then included only PCC-period outcomes with at least 100 positive samples in the subsequent model training and evaluation workflow. As a result, the number of eligible PCC outcomes could differ across periods, allowing us to maximize the number of PCC-period prediction models. A total of 169 PCC-period combinations were eligible for model training and evaluation across four periods, as illustrated in Fig. 1.

**Fig. 1.**
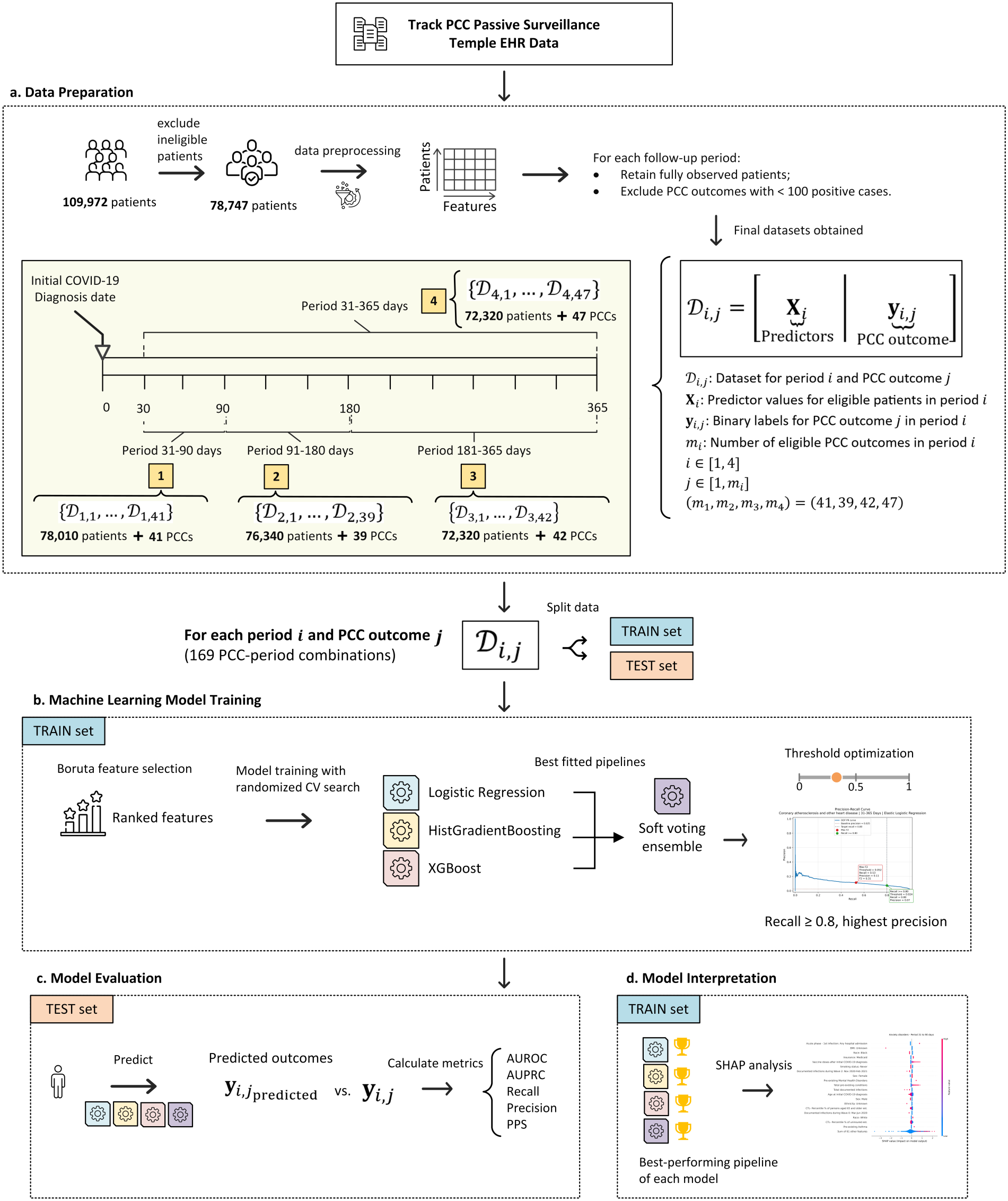
Overall analytic workflow

### 2.6. Machine Learning Model Training and Evaluation

The model training and evaluation workflow described in this section was applied independently to each of the 169 PCC-period combinations.

#### 2.6.1. Stratified Train-Test Split

For each PCC-period, the entire dataset was split into training (80%) and testing (20%) sets, stratified by the outcome label. The stratified split ensures the ratio of positive to negative samples in the training and testing datasets is the same as in the original preprocessed dataset.

#### 2.6.2. Feature and Model Selection

The study employed Boruta – an advanced feature selection algorithm [18], consistent with a previous study that predicted conventional PCC [6]. This selector works by iteratively testing the importance of each feature by comparing it against random, synthetic features (called “shadow features) created from shuffled data. Features that consistently demonstrate higher importance than the shadow features are deemed relevant. The output from Boruta is a ranked list of features, ordered from 1 to n, with 1 being the highest ranking.

Boruta feature selection was performed once on the full training dataset for each PCC outcome, and the resulting feature ranking was reused during hyperparameter tuning to reduce computational burden, given the large number of models to be tuned. To identify the combination of features that benefits the modeling, the study trained predictive models using different feature subsets by selecting the top-ranked features, such as the top 40, 60, 80, 100, 140 features, and a full 165-feature set.

We included one linear machine learning model – Logistic Regression [19], two non-linear models – XGBoost [20] and HistGradientBoostingClassifier [21], and one soft voting ensemble [22]. Logistic Regression was chosen due to its simplicity and widespread use in classification studies. XGBoost is a powerful gradient boosting algorithm that is well-suited for handling large, high-dimensional datasets and has demonstrated strong performance in predictive modeling. Similarly, HistGradientBoostingClassifier is a more recent gradient boosting implementation optimized for large datasets. The soft voting ensemble was additionally developed to combine the predicted probabilities by averaging the probabilities generated by the three component models – Logistic Regression, HistGradientBoosting, and XGBoost, leveraging the complementary of different learning mechanisms captured by the three models.

#### 2.6.3. Hyperparameter Tuning

The study employed RandomizedSearchCV with 3-fold cross-validation, and the number of random-parameter combinations (n_iters) = 40 to tune hyperparameters for all machine learning models. For each eligible PCC-period outcome, hyperparameters of a model were selected through evaluation using cross-validation within the training data only – repeated fitting k-1 folds and testing on the remaining fold. The tuning process was evaluated using the average AUPRC (Area Under Precision-Recall Curve) score to determine the best-performing pipelines per model – best Logistic regression pipeline, best XGBoost pipeline, and best HistGradientBoosting pipeline.

The above tuning approach was chosen after thoughtful considerations and experiments. We conducted some experiments on PCC-period data with the largest and smallest PCC prevalence, using both GridSearchCV and RandomizedSearchCV with 3- to 5-fold cross-validation. Grid search is computationally expensive (e.g., given a model with param grid of 7 parameters, 3 values each, multiplied by 5 folds, will repeatedly fit and test models 10,935 times (3^*7*^ × 5) for one PCC-period). Additionally, given substantial variation in PCC outcome prevalence, using the same param grid in grid search for all PCCs may not be optimal. Whereas Randomized search allows us to control the number of random-parameter combinations that will be formed among a broad, pre-specified hyperparameter space, fit and evaluate the model using cross-validation. We also tried different n_iters from 20 to 50 to find the optimal value. Furthermore, our study objective was to evaluate and compare predictability across many PCC outcomes, rather than to optimize a predictive model for every PCC. Therefore, we believe that the above chosen approach was the most appropriate for our study.

#### 2.6.4. Operating Threshold Optimization

Threshold optimization was necessary because the conventional 0.5 cutoff when measuring threshold-dependent metrics (e.g., recall, precision) was not appropriate for low prevalence and substantial class imbalance [23,24]. For each PCC-period, each base model’s threshold was optimized after obtaining the best-performing pipelines. This process was performed using only the training data, preserving the held-out test set for final unbiased evaluations. Firstly, each best base-model pipeline was cloned, which froze selected features and hyperparameters but had not been trained. Secondly, the pipeline was evaluated with five-fold cross-validation on the training cohort. This creates one predicted probability for every training patient, but each prediction comes from a model that did not train on that patient. Then, a precision-recall curve was built to evaluate many possible thresholds. We chose the optimized threshold as the value that yields the highest precision while recall ≥ 0.8. This recall-constrained strategy was determined because the study emphasized identification of patients at risk for PCC and therefore prioritized minimizing false negatives (missed PCC outcomes). This strategy was also previously employed in predictive studies using imbalanced data; for example, Yang et al. used recall ≥ 0.85 for COVID-19 detection [25], Fujiwara et al. chose recall ≥ 0.8 to recognize bone penetration [26]; therefore, 0.8 was chosen for our study for clinical acceptance, given that there was substantial low prevalence PCCs in our dataset. After that, for the ensemble model, each patient’s ensemble probability was calculated by averaging predicted probabilities generated from the base-model pipelines.

The remaining process for this model followed the same rules as the base models to select a separate soft-voting threshold. The resulting PCC-period-specific thresholds were then fixed and applied without further modification to the model evaluation process.

#### 2.6.5. Model Evaluation and Interpretation

AUPRC and AUROC (Area Under the Receiver Operating Characteristic curve) were calculated to evaluate how well a model distinguishes between positive and negative classes. Both metrics are commonly used when dealing with severely imbalanced data [27,28]. Both AUPRC and AUROC were measured with 95% confidence intervals estimated using 1,000 bootstrap resamples of the held-out test set. AUPRC lift was additionally calculated as the ratio of AUPRC to the corresponding outcome prevalence. AUPRC lift reflects how much better the model performs compared with random prediction based on outcome prevalence (so-called random guessing) [29].We added this lift metric because AUPRC is affected by outcome prevalence, whereas PCC prevalence varied substantially across outcomes and periods, so it is not directly comparable across PCC-period outcomes with very different positive rates. The baseline, no-skill AUPRC is approximately equal to the outcome prevalence. For example, a PCC-period with 30% positives has a no-skill AUPRC around 0.30, while a PCC-period with 1% positives has a no-skill AUPRC around 0.01. Therefore, the same absolute AUPRC value from different PCC-periods can represent very different levels of improvement over baseline. In addition, recall (sensitivity) and precision (positive predicted value) were also included to characterize threshold-dependent operating performance. Recall represents the proportion of patients who developed a PCC that were correctly identified by the model. Precision quantifies the proportion of patients identified at a selected threshold who actually developed the PCC.

To provide an overall measure of predictability across heterogeneous PCC outcomes, we proposed a composite score – PCC Predictability Score (PPS) that combined AUROC, AUPRC, recall, and precision with prespecified weights. This approach has been used in previous machine learning studies in medicine to summarize multiple metrics into a single score for model comparison [30–32]. Our scores are calculated using the following formula: ***PCC Predictability Score*** (***PPS***) = [(0.25 × *nAUROC*) + (0.55 × *nAUPRC*) + (0.05 × *Recall*) + (0.15 × *Precision*)] × 100. With AUROC was normalized as *nAUROC*= (*AUROC−* 0.5)/0.5, so that a value of 0 represents no-skill discrimination and 1 represents perfect discrimination [33]. Similarly, *nAURPC*= (*AUPRC− Prevalence*)/(1 *− Prevalance*), so that a value of 0 represents no-skill discrimination and 1 represents perfect discrimination based on prevalence. We assigned the largest weight to AUPRC because all PCC outcomes were imbalanced, and AUPRC is more informative than AUROC when evaluating rare outcomes [27]. Recall received the smallest weight because the probability threshold had already been optimized to achieve a target recall of 0.80. The PPS was used as the main metric to rank the overall predictability of PCC-period outcomes, while the individual performance metrics were also reported for interpretation.

Using the best pipeline per PCC-period, SHAP (SHapley Additive exPlanations) [34,35] was employed to interpret each model by quantifying the contribution of each feature to the model’s output. If the best-performing model of a PCC-period is a soft voting ensemble, the fitted XGBoost pipeline from the same PCC-period will be used as the representative model to conduct SHAP interpretation. This is because the soft voting ensemble does not provide a single directly interpretable model structure. SHAP values were calculated for every feature across all samples in the same training set. The SHAP values were then visualized using SHAP bar plot representing global feature importance and SHAP beeswarm plot summarizing how the top features impact the model’s output.

### 2.7. Statistical Analysis

All statistical analyses were conducted using Python (version 3.12.0). Descriptive statistics were generated separately for each period using the corresponding processed dataset. Within each period, patients were classified as having no PCC or at least one PCC, and descriptive characteristics were summarized within these two groups. Continuous variables were summarized as mean (SD) or median (IQR). Binary variables and selected zero-inflated count variables redefined as event presence were summarized as No. (%), using the corresponding PCC-status group as the denominator.

## 3. Results

### 3.1. Patients and PCC Outcomes

Table 1 described characteristics of representative variables within the aggregated 31-365-day period. After excluding ineligible patients and PCC outcomes, the final period-specific analytic datasets included 78,010 patients and 41 PCCs for the 31-90-day period, 76,340 patients and 39 PCCs for the 91-180-day period, 72,320 patients and 42 PCCs for the 181-365-day period, and 72,320 patients and 47 PCCs for the broad 31-365-day period. The full descriptive statistics of all four periods is provided in Supplementary Table S3.

**Table 1.** Patient characteristics by PCC status within 31-365 days.

| Variable | Period 31 - 365 days |  | Variable | Period 31 - 365 days |  |
|  | No PCC<br>(n=45,440) | At least 1 PCC<br>(n=26,880) |  | No PCC<br>(n=45,440) | At least 1 PCC<br>(n=26,880) |
|---|---|---|---|---|---|
| Age at initial COVID-19 diagnosis, mean (SD) | 44.21 (17.04) | 51.78 (17.38) | **Any severe illness during acute COVID-19 infection, no. (%)** |  |  |
| **Sex, no. (%)** |  |  | Initial infection | 1833 (4.03%) | 3036 (11.29%) |
| Female | 28002 (61.62%) | 16790 (62.46%) | Second infection | 78 (0.17%) | 188 (0.70%) |
| Male | 17425 (38.35%) | 10090 (37.54%) | **Any COVID-19 medication ordered during acute infection, no. (%)** |  |  |
| Unknown | 13 (<0.10%) | <10 | Initial infection | 2593 (5.71%) | 4701 (17.49%) |
| **Race, no. (%)** |  |  | Second infection | 257 (0.57%) | 519 (1.93%) |
| Alaska Native | 272 (0.60%) | 186 (0.69%) | **Documented COVID-19 infections,<br>no. (%)** |  |  |
| Asian | 129 (0.28%) | 52 (0.19%) | 1 infection | 40740 (89.66%) | 24392 (90.74%) |
| Black | 18356 (40.40%) | 10515 (39.12%) | 2 infections | 4490 (9.88%) | 2330 (8.67%) |
| Islander | <10 | <10 | ≥ 3 infections | 210 (0.46%) | 158 (0.59%) |
| Multi Racial | <10 | <10 | **Documented infection by pandemic wave, no. (%)** |  |  |
| Other | 3686 (8.11%) | 1926 (7.17%) | Wave 0: Mar-Jun 2020 | 5479 (12.06%) | 2705 (10.06%) |
| Unknown | 12744 (28.05%) | 7794 (29.00%) | Wave 1: Jul-Oct 2020 | 3589 (7.90%) | 1686 (6.27%) |
| White | 10248 (22.55%) | 6404 (23.82%) | Wave 2: Nov 2020-Feb 2021 | 12028 (26.47%) | 5622 (20.92%) |
| **Ethnicity, no. (%)** |  |  | Wave 3: Mar-Jun 2021 | 4851 (10.68%) | 2350 (8.74%) |
| Hispanic | 11227 (24.71%) | 7915 (29.45%) | Wave 4: Jul-Nov 2021 | 3730 (8.21%) | 1823 (6.78%) |
| Not Hispanic | 30207 (66.48%) | 17959 (66.81%) | Wave 5: Dec 2021-Feb 2022 | 11002 (24.21%) | 6591 (24.52%) |
| Unknown | 4006 (8.82%) | 1006 (3.74%) | Wave 6: Mar 2022-Nov 05 2023 | 8173 (17.99%) | 7089 (26.37%) |
| **COVID-19 vaccination doses,<br>no. (%)** |  |  | Post-pandemic: After Nov 05 2023 | 1426 (3.14%) | 1609 (5.99%) |
| Before initial COVID-19 diagnosis | 10307 (22.68%) | 9940 (36.98%) | **Pre-COVID-19 clinical history, no (%)** |  |  |
| After initial COVID-19 diagnosis | 17790 (39.15%) | 11619 (43.23%) | 0 pre-existing conditions | 34670 (76.30%) | 12182 (45.32%) |
| **Hospital admissions during acute COVID-19 infection, no. (%)** |  |  | 1-2 pre-existing conditions | 8494 (18.69%) | 8609 (32.03%) |
| Initial infection | 2630 (5.79%) | 4529 (16.85%) | 3-4 pre-existing conditions | 1768 (3.89%) | 3932 (14.63%) |
| Second infection | 174 (0.38%) | 371 (1.38%) | 5+ pre-existing conditions | 508 (1.12%) | 2157 (8.02%) |

### 3.2. Feature Selection

Boruta feature selection was performed separately for each PCC-period pipeline using the training dataset. The complete feature-selection results, including feature rankings and selection status (Confirmed/Tentative) for each PCC-period outcome, are reported in Supplementary Table S4. To visualize feature-selection patterns, we summarized cross-period feature stability using a heatmap of the most frequently selected features across PCC outcomes (Fig. 2). Age at initial COVID-19 diagnosis, census tract population density, and total pre-existing conditions were repeatedly prioritized across multiple PCC outcomes and follow-up windows.

**Fig. 2.**
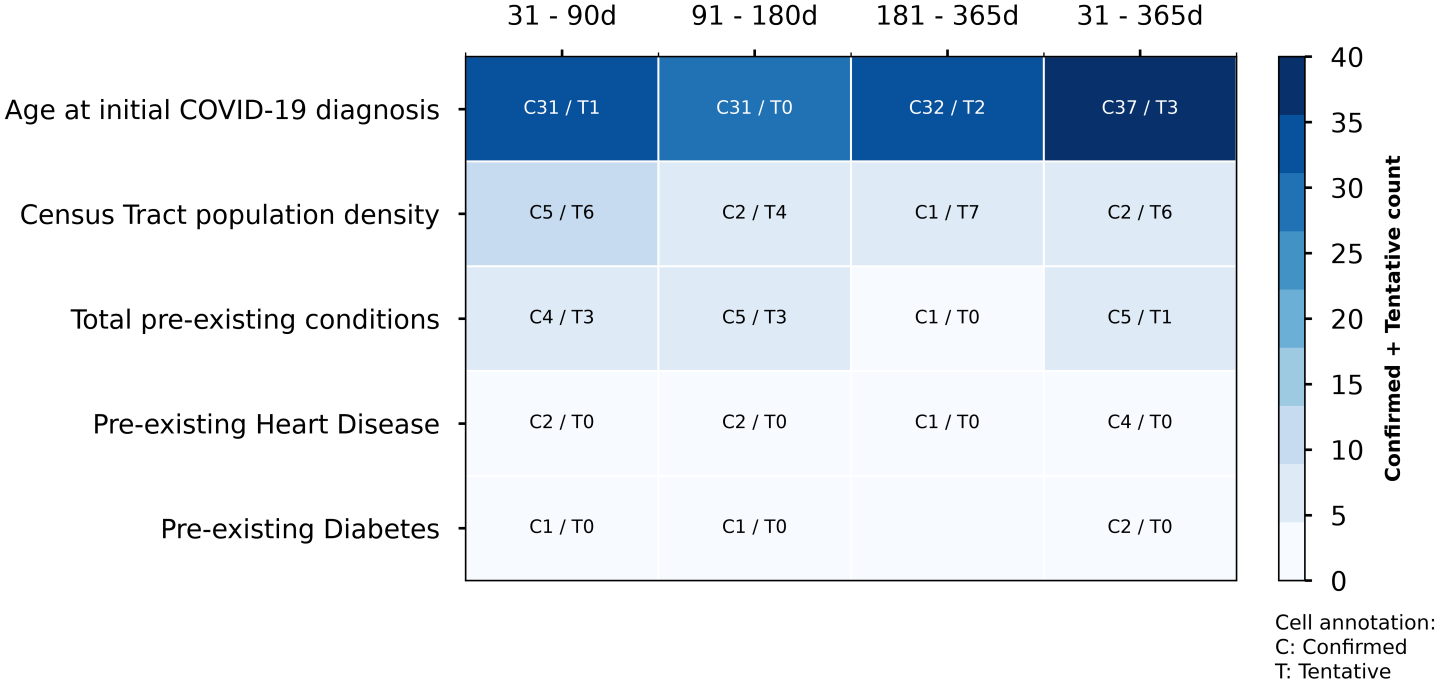
Top five features across PCCs and periods from Boruta feature selection The figure summarizes the most frequently selected features across all PCC outcomes across periods. Cell intensity represents the total number of confirmed and tentative Boruta selections, and cell annotations report the confirmed and tentative counts separately.

The hyperparameter tuning processes using RandomizedSearchCV resulted in varying number of optimal features across models and periods. Logistic Regression generally selected 60-100 features, although larger feature sets were favored during the combined 31-365-day period. HistGradientBoosting most commonly selected 80-140 features. XGBoost showed the greatest variation in the optimal number of features and selected all available features for several PCC outcomes.

### 3.3. Model Performance

Detailed performance for all specific PCC outcomes is presented in the Supplementary Table S5. Figure 3 showed that the distributions of individual metrics were generally consistent with the PPS across periods. AUPRC lift, AUROC, and recall showed broadly similar patterns across periods, suggesting that the composite score PPS was aligned with overall class discrimination. However, precision showed a more distinct pattern: higher values in the 31-365-day period than in other periods (0.018-0.50 vs. near-zero to ~0.20). This likely contributed to the higher composite scores in the 31-365-day period (~11-49), compared with the next highest period, 31-90 days (~8-33). Thus, the higher overall predictability in the 31-365-day period appears to be partly driven by improved precision while maintaining comparable AUPRC lift, AUROC, and recall patterns. These findings suggest that the PPS provides a reasonable summary for ranking the predictability of PCC-periods with the highest score observed in the broad 31-365-day period (48.74).

**Fig. 3.**
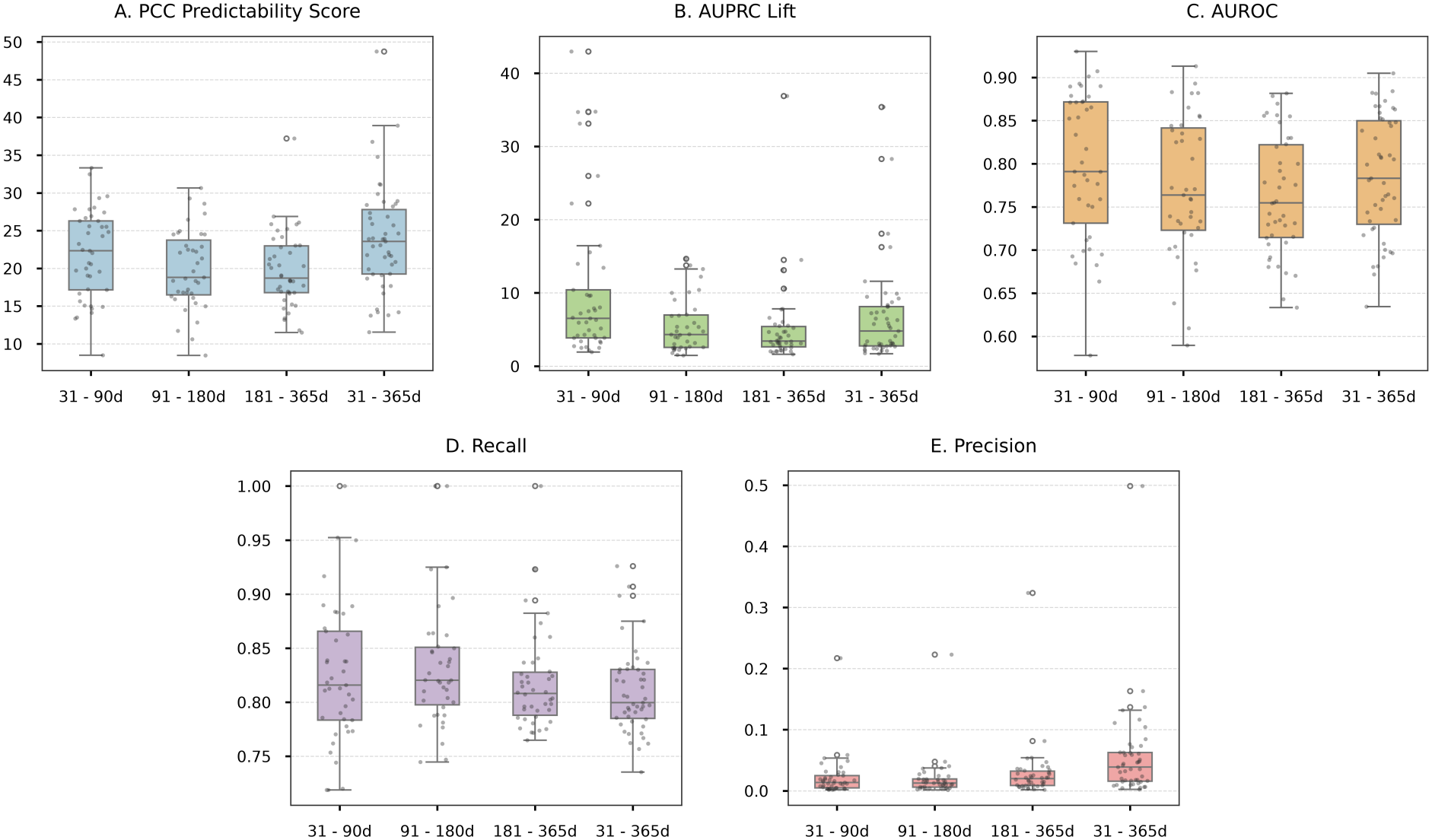
Distribution of PPS and component model performance metrics across follow-up periods

Table 2 summarizes top five ranked PCC-model for each period based on the PPS and also reports detailed component metrics. The composite reference outcome, Any PCC, ranked first across periods, with the PPS values ranging from 30.65 to 48.74. Congestive heart failure, and kidney disease were also consistently among the top four outcomes across all periods. Type 2 diabetes and cognitive disorders remained above the 75th percentile of PPS across all periods. In contrast, autoimmune diseases, circulatory signs and symptoms, dermatologic conditions, esophageal disorders, muscle disorders, headache, and mental health signs and symptoms consistently fell below the 25th percentile of PPS across all periods.

**Table 2.**
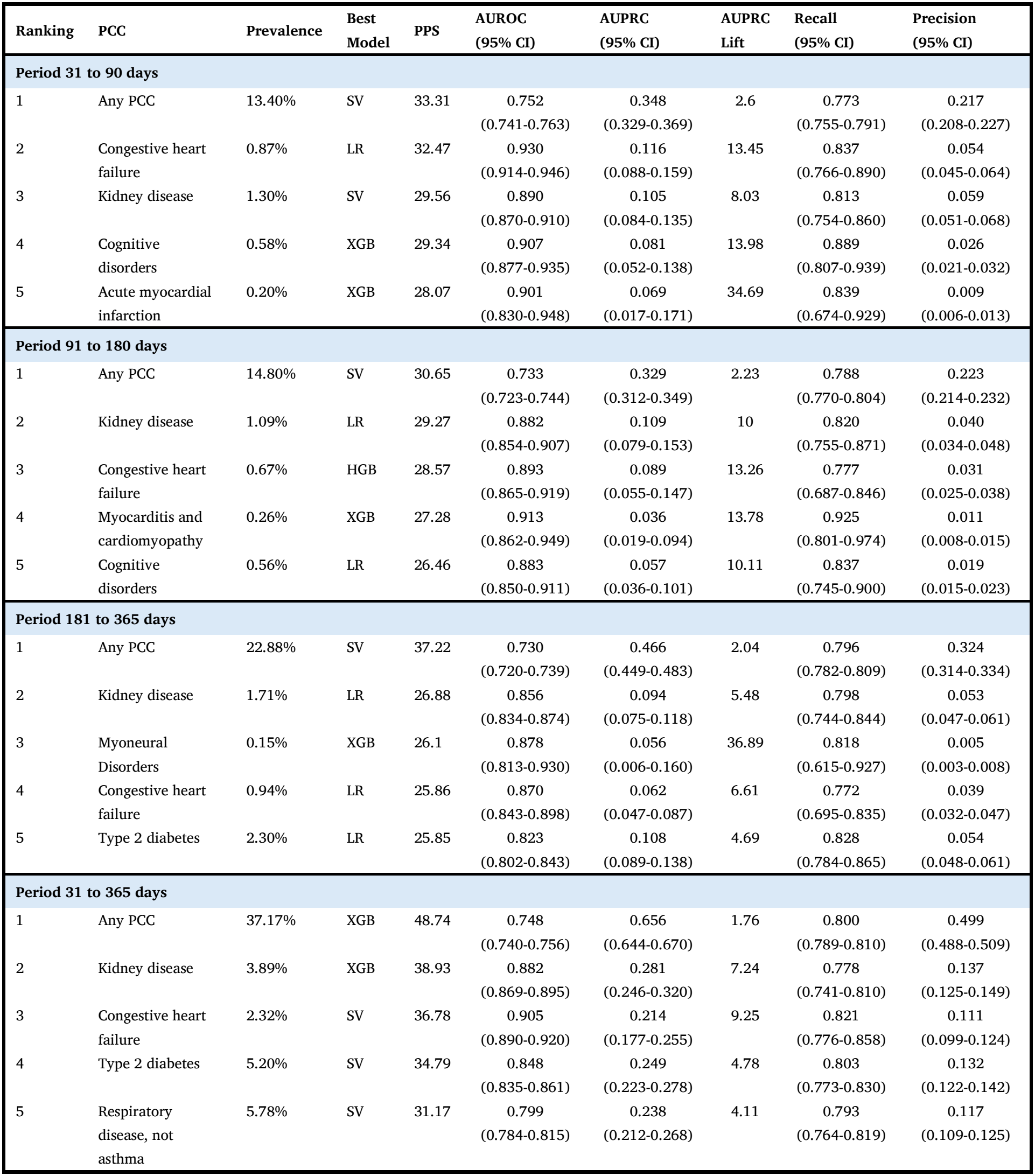
Top five PCC-model in each follow-up period ranked by PCC Predictability Score. The table summarizes the five highest-ranked PCC predictive models within each follow-up period based on the PCC Predictability Score. Model abbreviation: LR = Logistic Regression, HGB = HistGradientBoosting, XGB = XGBoost, and SV = Soft Voting Ensemble. Source data is provided in Supplementary Table S4.

| **Ranking** | **PCC** | **Prevalence** | **Best Model** | **PPS** | **AUROC (95% CI)** | **AUPRC (95% CI)** | **AUPRC Lift** | **Recall (95% CI)** | **Precision (95% CI)** |
|---|---|---|---|---|---|---|---|---|---|
| **Period 31 to 90 days** |  |  |  |  |  |  |  |  |  |
| 1 | Any PCC | 13.40% | SV | 33.31 | 0.752 (0.741-0.763) | 0.348 (0.329-0.369) | 2.6 | 0.773 (0.755-0.791) | 0.217 (0.208-0.227) |
| 2 | Congestive heart failure | 0.87% | LR | 32.47 | 0.930 (0.914-0.946) | 0.116 (0.088-0.159) | 13.45 | 0.837 (0.766-0.890) | 0.054 (0.045-0.064) |
| 3 | Kidney disease | 1.30% | SV | 29.56 | 0.890 (0.870-0.910) | 0.105 (0.084-0.135) | 8.03 | 0.813 (0.754-0.860) | 0.059 (0.051-0.068) |
| 4 | Cognitive disorders | 0.58% | XGB | 29.34 | 0.907 (0.877-0.935) | 0.081 (0.052-0.138) | 13.98 | 0.889 (0.807-0.939) | 0.026 (0.021-0.032) |
| 5 | Acute myocardial infarction | 0.20% | XGB | 28.07 | 0.901 (0.830-0.948) | 0.069 (0.017-0.171) | 34.69 | 0.839 (0.674-0.929) | 0.009 (0.006-0.013) |
| **Period 91 to 180 days** |  |  |  |  |  |  |  |  |  |
| 1 | Any PCC | 14.80% | SV | 30.65 | 0.733 (0.723-0.744) | 0.329 (0.312-0.349) | 2.23 | 0.788 (0.770-0.804) | 0.223 (0.214-0.232) |
| 2 | Kidney disease | 1.09% | LR | 29.27 | 0.882 (0.854-0.907) | 0.109 (0.079-0.153) | 10 | 0.820 (0.755-0.871) | 0.040 (0.034-0.048) |
| 3 | Congestive heart failure | 0.67% | HGB | 28.57 | 0.893 (0.865-0.919) | 0.089 (0.055-0.147) | 13.26 | 0.777 (0.687-0.846) | 0.031 (0.025-0.038) |
| 4 | Myocarditis and cardiomyopathy | 0.26% | XGB | 27.28 | 0.913 (0.862-0.949) | 0.036 (0.019-0.094) | 13.78 | 0.925 (0.801-0.974) | 0.011 (0.008-0.015) |
| 5 | Cognitive disorders | 0.56% | LR | 26.46 | 0.883 (0.850-0.911) | 0.057 (0.036-0.101) | 10.11 | 0.837 (0.745-0.900) | 0.019 (0.015-0.023) |
| **Period 181 to 365 days** |  |  |  |  |  |  |  |  |  |
| 1 | Any PCC | 22.88% | SV | 37.22 | 0.730 (0.720-0.739) | 0.466 (0.449-0.483) | 2.04 | 0.796 (0.782-0.809) | 0.324 (0.314-0.334) |
| 2 | Kidney disease | 1.71% | LR | 26.88 | 0.856 (0.834-0.874) | 0.094 (0.075-0.118) | 5.48 | 0.798 (0.744-0.844) | 0.053 (0.047-0.061) |
| 3 | Myoneural Disorders | 0.15% | XGB | 26.1 | 0.878 (0.813-0.930) | 0.056 (0.006-0.160) | 36.89 | 0.818 (0.615-0.927) | 0.005 (0.003-0.008) |
| 4 | Congestive heart failure | 0.94% | LR | 25.86 | 0.870 (0.843-0.898) | 0.062 (0.047-0.087) | 6.61 | 0.772 (0.695-0.835) | 0.039 (0.032-0.047) |
| 5 | Type 2 diabetes | 2.30% | LR | 25.85 | 0.823 (0.802-0.843) | 0.108 (0.089-0.138) | 4.69 | 0.828 (0.784-0.865) | 0.054 (0.048-0.061) |
| **Period 31 to 365 days** |  |  |  |  |  |  |  |  |  |
| 1 | Any PCC | 37.17% | XGB | 48.74 | 0.748 (0.740-0.756) | 0.656 (0.644-0.670) | 1.76 | 0.800 (0.789-0.810) | 0.499 (0.488-0.509) |
| 2 | Kidney disease | 3.89% | XGB | 38.93 | 0.882 (0.869-0.895) | 0.281 (0.246-0.320) | 7.24 | 0.778 (0.741-0.810) | 0.137 (0.125-0.149) |
| 3 | Congestive heart failure | 2.32% | SV | 36.78 | 0.905 (0.890-0.920) | 0.214 (0.177-0.255) | 9.25 | 0.821 (0.776-0.858) | 0.111 (0.099-0.124) |
| 4 | Type 2 diabetes | 5.20% | SV | 34.79 | 0.848 (0.835-0.861) | 0.249 (0.223-0.278) | 4.78 | 0.803 (0.773-0.830) | 0.132 (0.122-0.142) |
| 5 | Respiratory disease, not asthma | 5.78% | SV | 31.17 | 0.799 (0.784-0.815) | 0.238 (0.212-0.268) | 4.11 | 0.793 (0.764-0.819) | 0.117 (0.109-0.125) |

When predictability was examined across body systems, renal and endocrine PCCs generally showed high predictability, with 100% and 66.7% of their PCC-period combinations ranking above the 75th percentile of PPS, respectively. Cardiovascular, hematologic, liver, and respiratory PCCs also showed relatively high predictability, with the majority of their combinations ranking above the 50th percentile. In contrast, autoimmune diseases and dermatologic conditions consistently fell within the lowest quartile, while gastrointestinal, musculoskeletal, and sensory PCCs generally showed lower predictability. Neuropsychiatric PCCs showed substantial variation in predictability, with 38.5% of their combinations falling within the lowest quartile and 25.0% within the highest quartile. These results were illustrated in Supplementary Figures S1-S4.

When predictability was compared within each PCC across follow-up periods, 65.2% of PCCs showed greater predictability in the 31-90-day period than the later two periods (i.e., 91-180- and 181-365-day). The broad 31-365-day period produced the highest PPS for 60.9% PCC outcomes. Only 17.4% PCCs had slightly higher predictability in the later periods – 91-180- and 181-365-day – compared to the 31-90-day period. These results were illustrated in Fig. 4 and Supplementary Figures S5-S6. Together, these results suggested that PCCs may be easier to predict in the early stages following an individual’s initial COVID-19 diagnosis than in later periods.

**Fig. 4.**
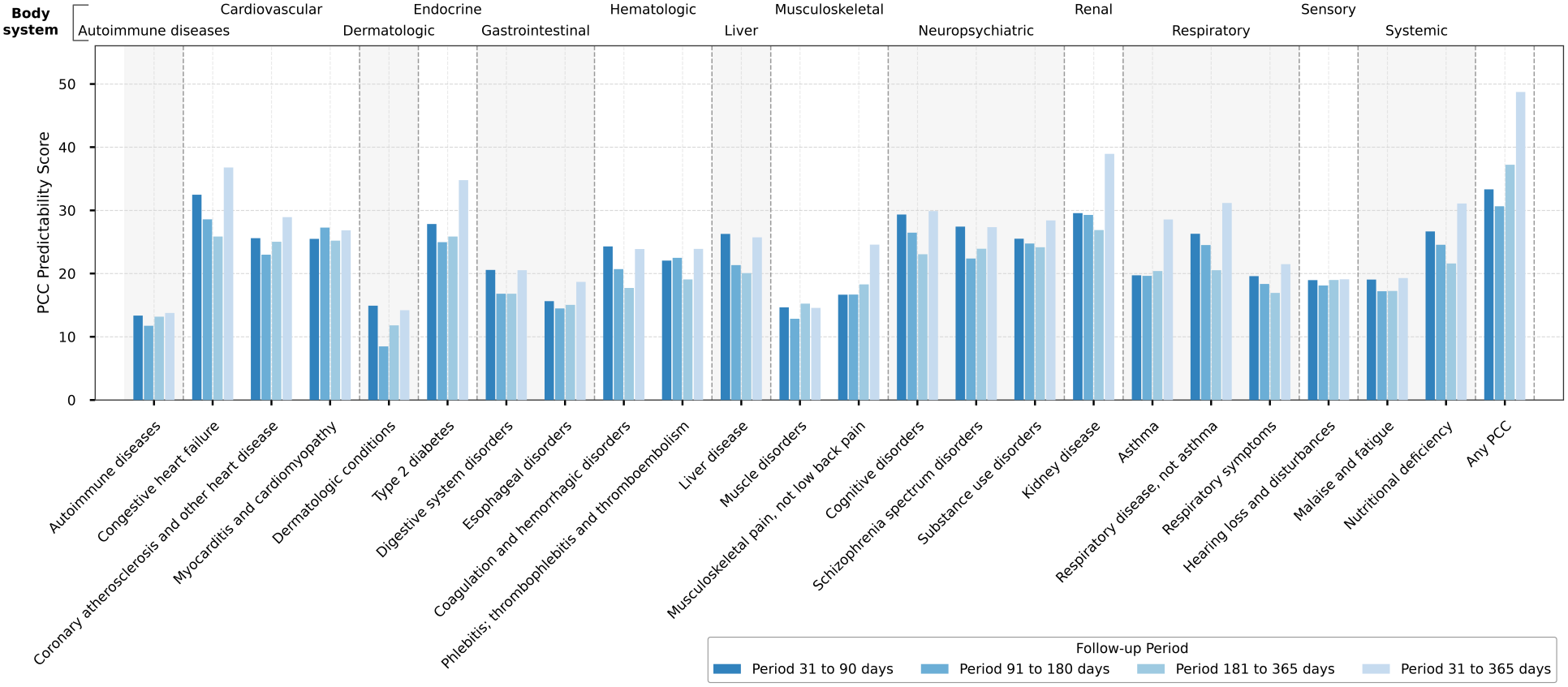
Predictability of the three highest-scoring post-COVID conditions by body system across four follow-up periods PCCs are ordered alphabetically within each body system, with ‘Any PCC’ displayed separately at the right. Each bar represents the best-performing model’s PCC Predictability Score for the corresponding follow-up period. The remaining PCCs were included in Supplementary Figures 5-6.

**Fig. 5.**
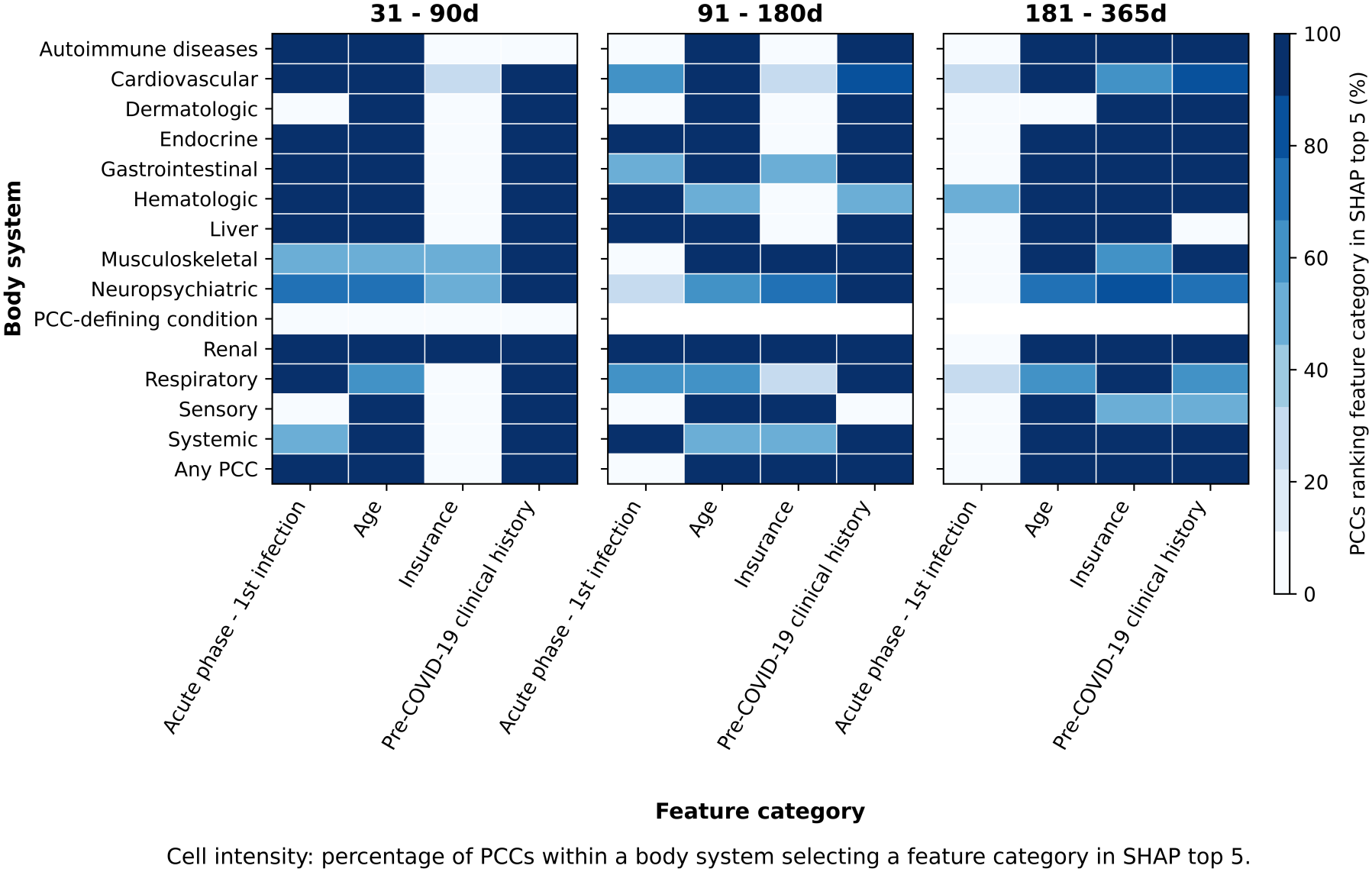
Selected prominent feature categories among the top five across body systems and follow-up periods For each PCC-period model, the top five features based on mean absolute SHAP values were grouped by feature category. Each category was counted only once per model, even if multiple features belonged to that category. Cell intensity indicates the percentage of eligible PCC models within each body system that included the category among their top five features. Four prominent feature categories are shown across three follow-up periods.

Among the highly predictable PCC-period outcomes (based on the ranking above the 75th percentile of PPS within each period), the soft voting ensemble was the best-performing algorithm for 18 outcomes (41.9%), followed by Logistic Regression for 12 outcomes (27.9%). HistGradientBoosting and XGBoost performed best for 6 and 7 outcomes, respectively. Although XGBoost was less frequently the best-performing algorithm overall, it achieved the highest performance for the two top-ranked PCC outcomes during the broad 31-365-day period.

### 3.4. Model Interpretability

Detailed SHAP results were reported in Supplementary Table S6. Age at initial COVID-19 diagnosis and the total number of pre-existing conditions were consistently prominent predictors across follow-up periods (Supplementary Figure S7). Age ranked among the three most important SHAP features for 74–81% of PCC outcomes, while pre-existing condition count appeared among the top three for 52–64%. These two features were especially consistent for the composite Any PCC outcome and for several body-system groups, including cardiovascular, gastrointestinal, musculoskeletal, neuropsychiatric, and respiratory outcomes.

Several body-system-specific patterns were also observed. Cardiovascular PCCs frequently prioritized age, pre-existing heart disease, and total pre-existing conditions. Endocrine PCCs were mainly characterized by pre-existing diabetes and age. Respiratory PCCs frequently ranked total pre-existing conditions, age, COVID-19 medications ordered during the initial COVID acute infection phase, and pre-existing asthma among the top three features. In particular, COVID-19 medications ordered during the initial acute infection were most prominent during the 31-90-day period across all conditions in this group.

Feature importance also differed by follow-up period. In the 31-90-day period, acute clinical characteristics during the initial infection were more prominent, with 78.0% of PCCs (9/13 body systems) ranked acute-phase clinical information among the top five features (Fig. 6). These included emergency admission, any hospital admission, total admissions, acute thrombosis, and prescription of any COVID-19 medication, suggesting that early PCC prediction captured severity of the initial infection. In contrast, acute clinical characteristics of the second and subsequent infections did not appear among the leading predictors in any follow-up periods. In later periods, insurance-related features, especially private insurance and uninsured status, appeared more often among the top five features (increasing from 35.9% of PCCs or 4/13 body systems in the 91-180-day period to 66.7% of PCCs or 10/13 body systems in the 91-181-365-day periods), while age and pre-existing condition burden remained important across periods. Beeswarm plots consistently showed that having private insurance or being uninsured was associated with lower model-predicted probability for these outcomes (partly illustrated in Supplementary Figure S8).

A distinct pattern was observed for the PCC-defining condition based on ICD-10 code U.099. Unlike most other PCC outcomes, this outcome was primarily driven by documented infection wave rather than age, comorbidity burden, or acute clinical severity. Although documented infection wave or post-pandemic infection-period features appeared among the top five features for 17 of 45 other PCCs, this pattern was much less common overall, and the shared signal was mainly Wave 6.

## 4. Discussion

In this study, we systematically examine the predictability of a wide range of PCC outcomes across 13 body systems and four follow-up periods. Each of the 169 PCC-period combinations was independently processed through our machine learning binary classification pipelines. We found that the composite ‘Any PCC’ outcome was the most predictable outcome across all periods based on PPS, with the AUROCs ranging from 0.730 to 0.752 across periods. This performance was similar to that reported by Antony et al. [6], but approximately 4% to 12% lower than other studies [7,8,10,11]. These differences may reflect differences in modeling goals and study design; they all generally focused on maximizing performance for a single composite PCC using more intensive hyperparameter tuning or more advanced algorithms, whereas our study focused on the predictability of a wide range of PCC outcomes rather than model performance.

Interestingly, the ICD-10 U.099-defined PCC outcome had only moderate PPS, falling within the 50th–75th percentile group, despite consistently high AUROCs ranging from 0.844 to 0.854. These AUROC values were generally higher than those reported in previous studies that defined composite PCC using the same ICD-10 code. However, its moderate PPS indicates that strong discrimination did not necessarily translate into similarly strong precision-recall performance or threshold-dependent performance. This finding further supports the importance of evaluating PCC predictability using multiple complementary metrics rather than AUROC alone. In addition, SHAP analysis suggested that this outcome may partly reflect temporal variation in clinical documentation and coding practices, rather than only differences in patients’ underlying clinical risk. Therefore, the relatively high AUROC for this outcome should be interpreted cautiously.

Regarding body systems, our findings were generally consistent with Zang et al. [13] in showing that PCC predictability differed substantially by outcome. In both studies, heart failure and kidney-related outcomes were among the more predictable PCCs, achieving AUROCs ranging from 0.870 to 0.93 and 0.856 to 0.890, respectively, in our study. However, our study additionally identified two more high-predictability PCC outcomes, including type 2 diabetes (AUROC: 0.823-0.863), and cognitive disorders (AUROC: 0.830-0.907). Both studies also found lower predictability for some symptom-based or neuropsychiatric outcomes, particularly headache; our finding that mental health signs and symptoms consistently fell below the 25th percentile is also broadly consistent with Zang et al.’s lower predictability for anxiety and depressive disorders. We additionally identified more low-predictability outcomes such as autoimmune diseases, circulatory signs and symptoms, dermatologic conditions, esophageal disorders, and muscle disorders.

By evaluating separate post-acute periods, our study showed that predictability did not follow a uniform temporal pattern across PCCs. However, most PCCs were more predictable in the 31-90-day period than the two later periods, suggesting that PCCs may be easier to predict closer to initial COVID-19 infection. Although the broad 31-365-day period yielded the highest predictability for more than half of the PCC outcomes, extending the follow-up period did not consistently improve predictability.

Our SHAP findings were broadly consistent with prior studies showing that PCC prediction is influenced by demographic characteristics, baseline comorbidity burden, and acute COVID-19 severity. Across studies, commonly identified predictors included age, sex, pre-existing comorbidities, acute infection severity, hospitalization or healthcare utilization, and medication-related factors [6–10,13]. In our study, age at initial COVID-19 diagnosis and total number of pre-existing conditions were the most consistent predictors across PCC outcomes and follow-up periods. This finding was consistent across both SHAP and Boruta analyses.

Our findings differed from existing literature in two ways. First, at body system level, we found that pre-existing conditions in the same body system as the developing PCC were often among the most important predictors, suggesting that prior organ-system vulnerability contributed to later PCC risk. For example, cardiovascular PCCs frequently prioritized pre-existing heart diseases, endocrine PCCs prioritized pre-existing diabetes, and respiratory PCCs prioritized pre-existing asthma. Importantly, under the PCC definitions established by the Track PCC workgroup, patients were excluded from a specific PCC outcome if they had the same ICD-10 diagnosis before infection. Thus, these patterns were unlikely to simply reflect carrying forward the same pre-infection diagnosis.

At the time of manuscript submission, the CDC estimated 4.2-14.8 million symptomatic COVID-19 illnesses had occurred in the United States between October 1 and December 12, 20206 [36]. Given the continued burden of COVID-19 and the potential for long-term health consequences, our findings have potential implications for healthcare systems and public health. For PCC outcomes identified as highly predictable in this study, healthcare systems could use prediction models to identify patients with relevant pre-existing conditions who may benefit from early screening and closer monitoring following COVID-19 infection. This could facilitate more efficient allocation of healthcare resources and planning of tailored post-COVID care based on patients’ risk profiles. From a public health perspective, these models could support targeted surveillance by identifying population groups at higher risk for specific PCC outcomes.

Second, at the timeline level, acute-phase clinical features were more prominent in the 31-90-day period, suggesting that the severity of the initial infection may be useful for early screening of post-acute outcomes and for guiding personalized follow-up or early intervention. This finding, together with the greater predictability of most PCCs in the 31-90-day period, suggests that characteristics of the initial infection may be particularly informative for early PCC prediction. In later periods, insurance-related features appeared more often among important features, which may reflect differences in healthcare access or financial barriers to care. These findings suggest that targeted follow-up may be especially important for patients without private insurance or with limited ability to cover out-of-pocket costs after the initial infection. Overall, our study extends prior work by showing that feature importance varied by specific PCC outcome and follow-up period.

Our study has several limitations. First, the study used data from a single health system, and the models were not externally validated in an independent cohort. Therefore, the generalizability and transportability of our findings to other populations, institutions, and care settings remain uncertain. Second, PCC outcomes were identified from routinely collected EHR data; therefore, conditions documented outside the health system or not recorded clinically may have been missed. Third, several specific PCC outcomes had very low prevalence, which reduced the number of positive cases available for model development and contributed to low precision for some outcomes despite favorable discrimination. We intentionally did not rebalance the data to preserve the naturally low prevalence of these PCC outcomes during model development, consistent with the approaches used by Tang et al. [8] and Dozier et al. [9]. This decision was further supported by Kim and Hwang [37], who demonstrated that resampling does not necessarily improve model performance and may even reduce it, particularly when evaluated using AUPRC. We also did not generate synthetic records, as excessive synthetic data may disrupt real data patterns. Finally, Boruta feature ranking was performed once using the full training set and reused during cross-validation rather than repeated within each fold. This may introduce some optimism into the cross-validation estimates; however, final model performance was evaluated on an independent held-out test set that was not used during feature selection or model tuning.

Future work can extend the current single-health-system cohort by incorporating data from multiple participating sites in the Track PCC project to include more diverse patient populations, as well as externally validate model performance to improve model generalizability. In addition, future studies can focus on the PCC outcomes identified as highly predictable in this study and develop more specialized prediction models using advanced approaches and more extensive hyperparameter tuning to determine whether predictive performance can be further improved beyond the broad modeling approaches employed in this study.

## 5. Conclusion

In conclusion, this study showed that machine-learning models can identify meaningful differences in predictability across specific PCC outcomes and follow-up periods. Some outcomes, such as composite any PCC, congestive heart failure, kidney disease, type 2 diabetes, and cognitive disorders, were more consistently predictable, while other outcomes were more difficult to predict. Most PCC outcomes were more predictable in the 31-90-day period than in later periods. Model interpretation identified age at initial COVID-19 diagnosis, total pre-existing conditions, and acute clinical information during initial infection, and body-system-specific pre-existing conditions were important features, with variation by outcome and period. Initial acute-phase clinical features were more prominent in the early period, while insurance-related features were more prominent in later periods.

These findings highlight the value of predicting specific PCC outcomes across separate follow-up periods rather than solely on a composite outcome. Prediction models for highly predictable PCC outcomes could benefit both healthcare systems and public health by supporting early risk identification, targeted surveillance, personalized post-COVID care, and more efficient allocation of healthcare resources. Future validation across different patient populations and healthcare settings is needed before clinical implementation.

## Ethics Statement

The study was approved by the Temple University Institutional Review Board (IRB #32340) under expedited review procedures.

## Acknowledgement

We would like to thank Dr. Resa M. Jones and Dr. Recai Yucel at Temple University for reviewing and providing valuable feedback on the figures, which helped refine the visual presentation of the findings in this manuscript.

## Data and code availability

Data used in this study are not available to the public. The source code for data preprocessing, machine learning modeling, and SHAP analysis is available at https://github.com/thanh-phantd/predict-post-covid-conditions.

## Declaration of generative AI and AI-assisted technologies in the manuscript preparation process

During the preparation of this work, the authors used ChatGPT (OpenAI) in order to proofread and improve the readability of the manuscript, generate sample Python code to guide the implementation of machine learning methods, and assist in developing Python code for data visualization. All figures were generated programmatically from the underlying research data and model outputs using reproducible computational methods. After using this tool/service, the authors reviewed and edited the content as needed and take full responsibility for the content of the published article.

## Appendix A. Supplementary material

Supplementary material accompanying this article includes supplementary tables (Microsoft Excel file format) and supplementary figures (PDF file format).

