## Supplementary Figures for "Are Post-COVID Conditions Equally Predictable? A Machine Learning Study Across Body Systems and Follow-up Periods"


**List of supplementary figures**



**Figure S1.** Predictability of post-COVID conditions by body system during period 31-90 days ... 2

**Figure S2.** Predictability of post-COVID conditions by body system during period 91-180 days ... 3

**Figure S3.** Predictability of post-COVID conditions by body system during period 181-365 days ... 4

**Figure S4.** Predictability of post-COVID conditions by body system during period 31-365 days ... 5

**Figure S5.** Predictability of post-COVID conditions across follow-up periods (part 1/2): Autoimmune diseases to Musculoskeletal body systems ... 6

**Figure S6.** Predictability of post-COVID conditions across follow-up periods (part 2/2): Neuropsychiatric through the remaining body systems and Any PCC ... 7

**Figure S7.** Features most frequently ranked among the top three predictors of post-COVID conditions based on absolute SHAP values ... 8

**Figure S8.** SHAP beeswarm plots for ‘Any PCC’ outcome ... 9

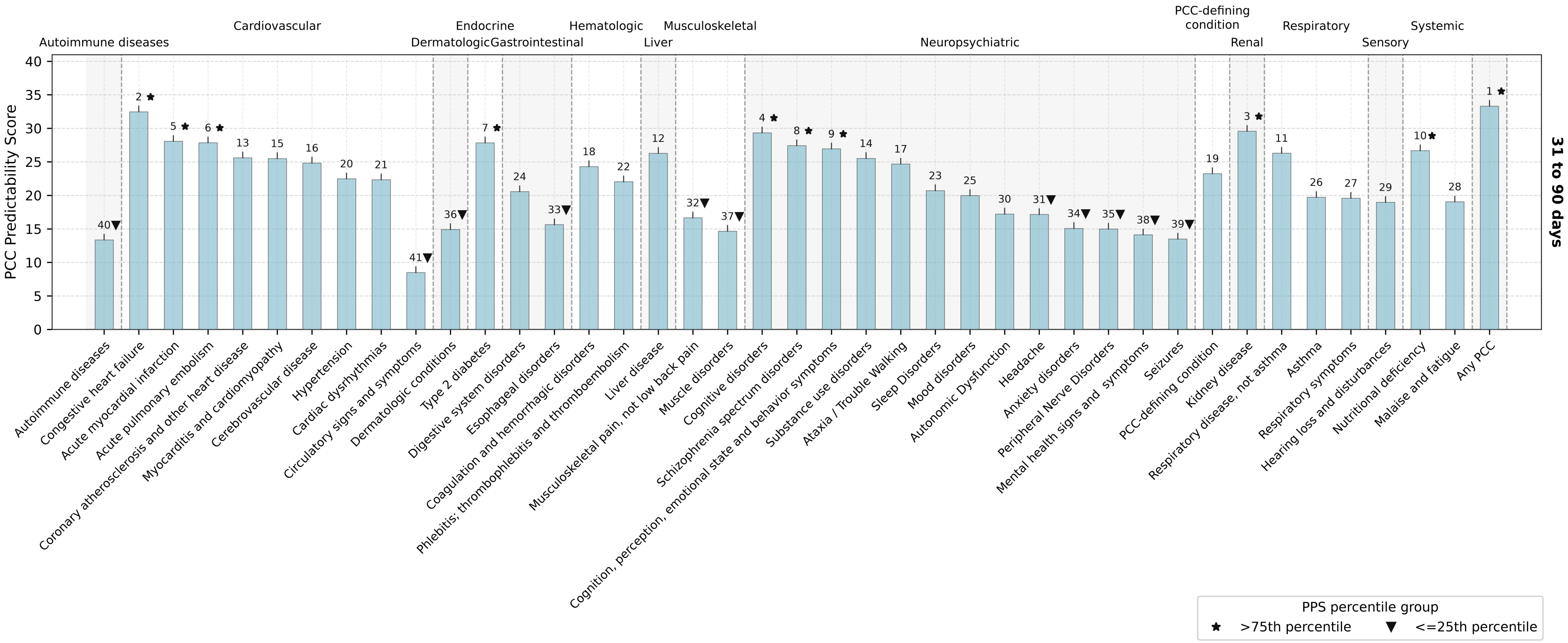


**Figure S1.** Predictability of post-COVID conditions by body system during period 31-90 days

**Applied to Figures S1-S4:** Each bar represents the highest score achieved for a PCC-period outcome among evaluated machine learning models. PCC outcomes are grouped by body system at the top. Rank labels indicate the relative ranking of PCC outcomes by PPS within a period. Icons are shown next to the rank labels when a bar belongs to one of two groups: ★ for PPS values $>$ 75th percentile, ▼ for PPS values $\leq$ 25th percentile.

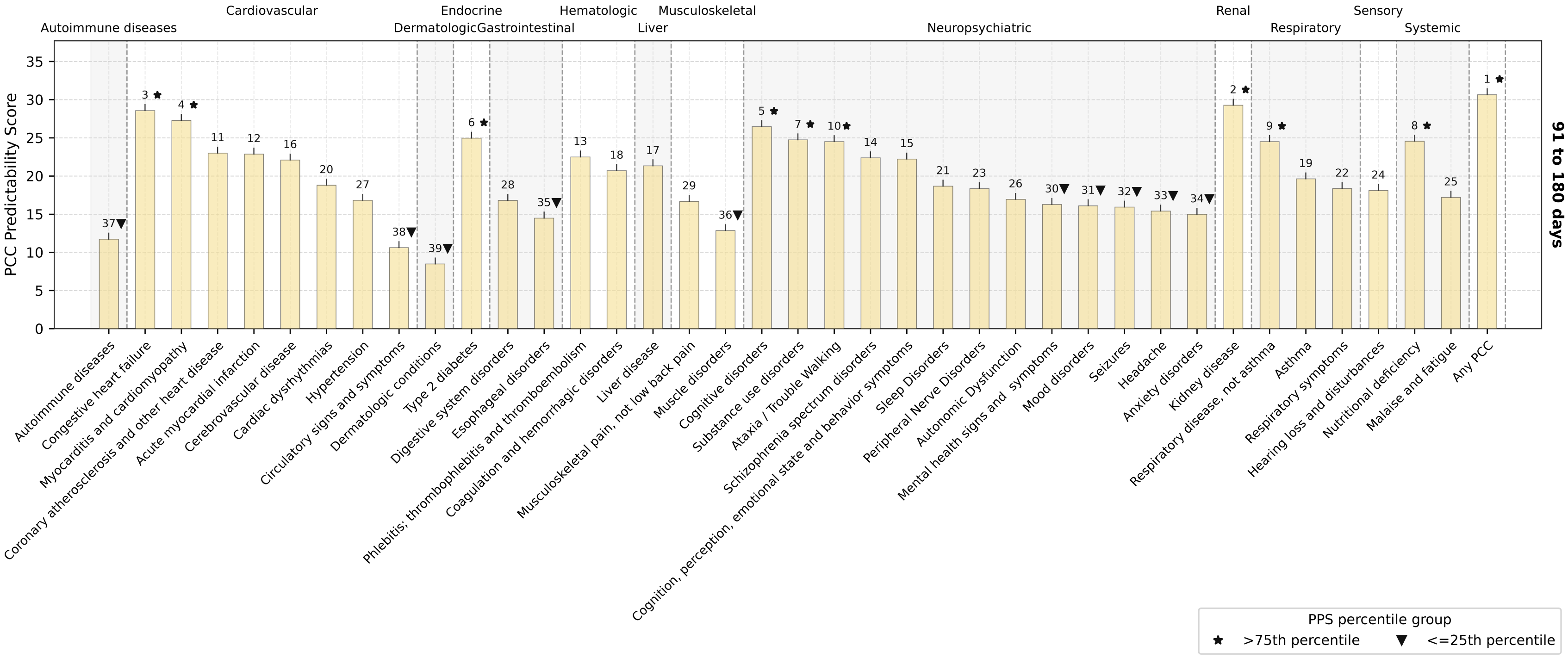


**Figure S2.** Predictability of post-COVID conditions by body system during period 91-180 days

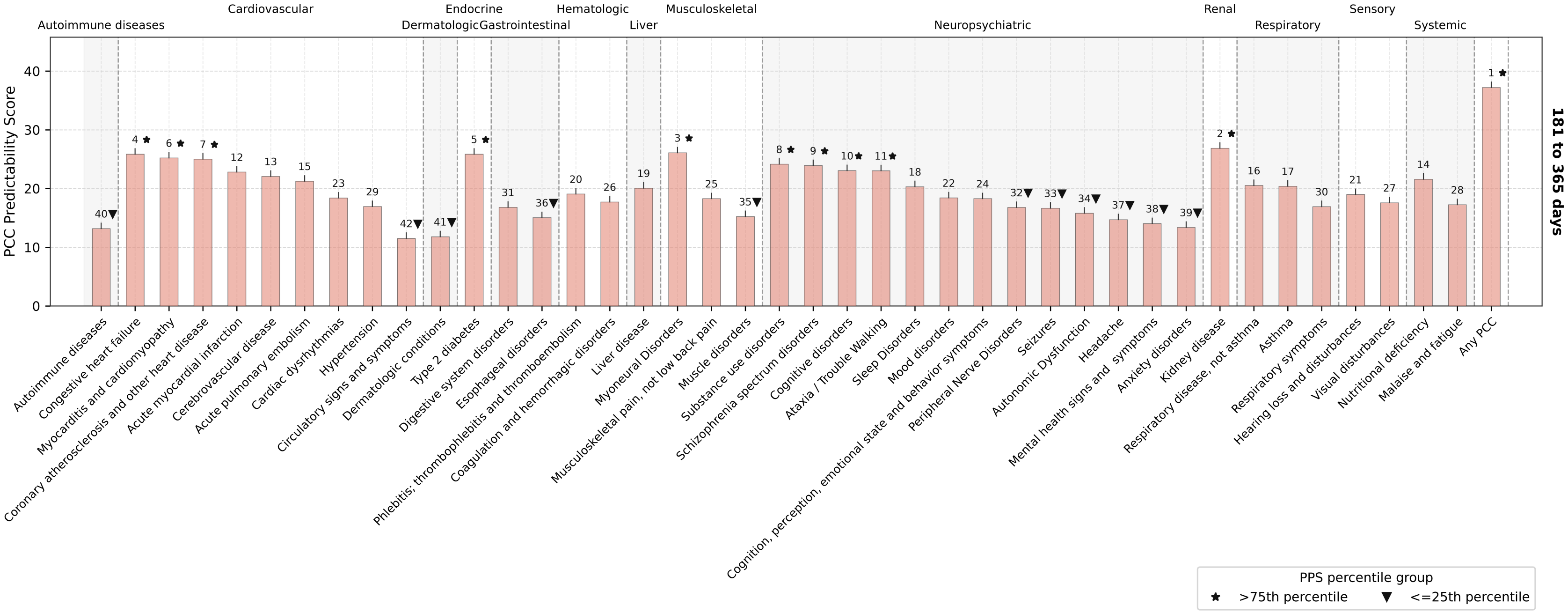


**Figure S3.** Predictability of post-COVID conditions by body system during period 181-365 days

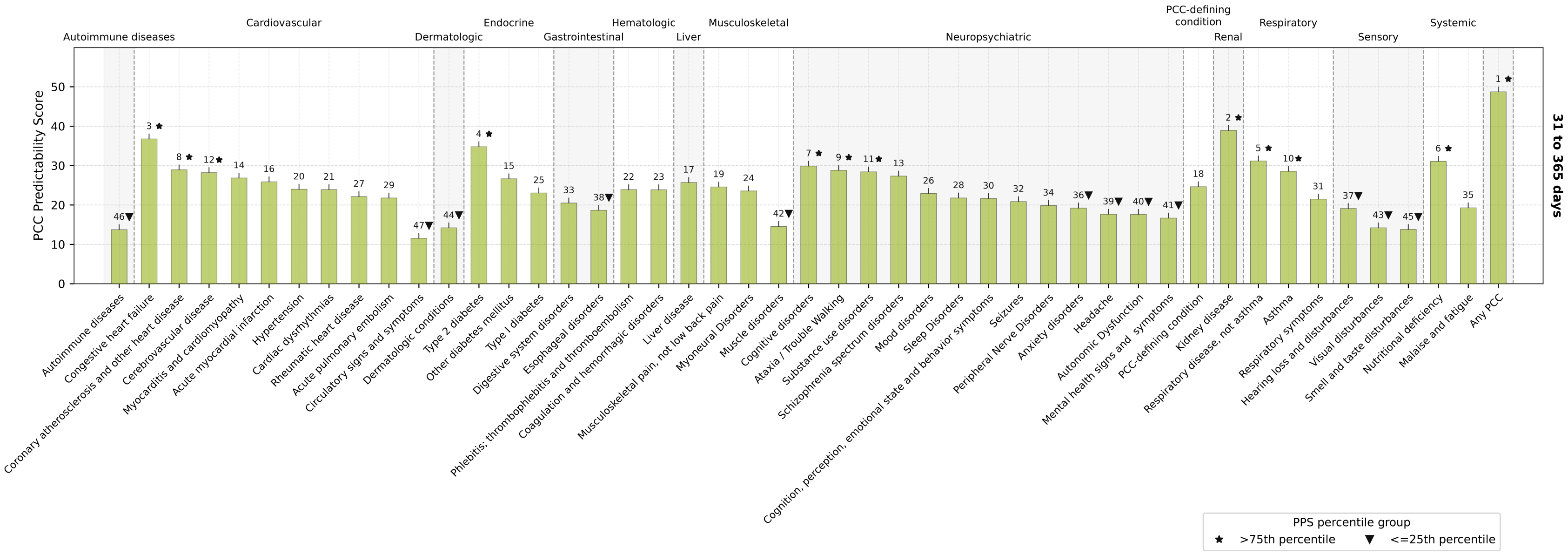


**Figure S4.** Predictability of post-COVID conditions by body system during period 31-365 days

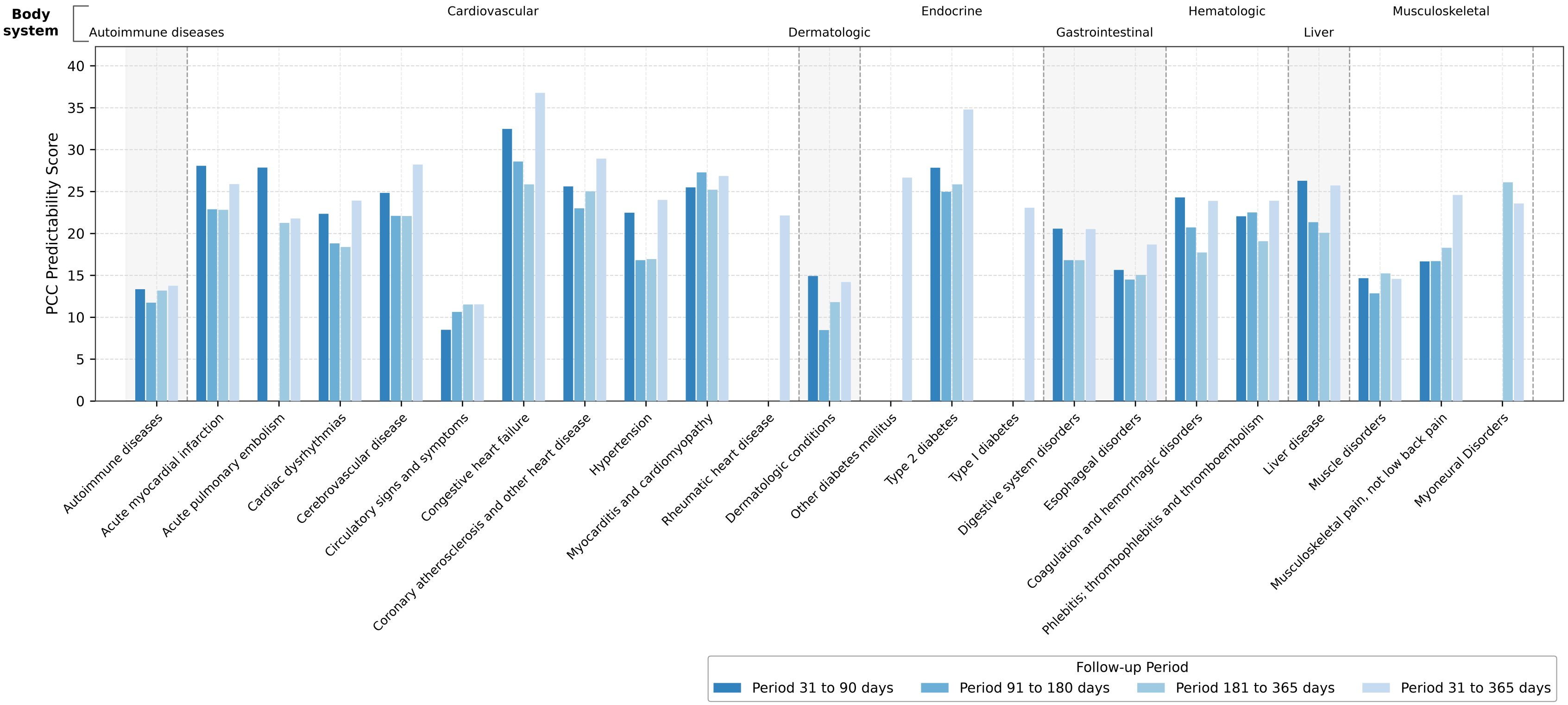


**Figure S5.** Predictability of post-COVID conditions across follow-up periods (part 1/2): Autoimmune diseases to Musculoskeletal body systems

**Applied to Figures S5-S6:** PCCs are ordered alphabetically within each body system. Each bar represents the best-performing model’s PCC Predictability Score for the corresponding follow-up period. A missing bar indicates that the PCC–period combination was not eligible for inclusion in the study.

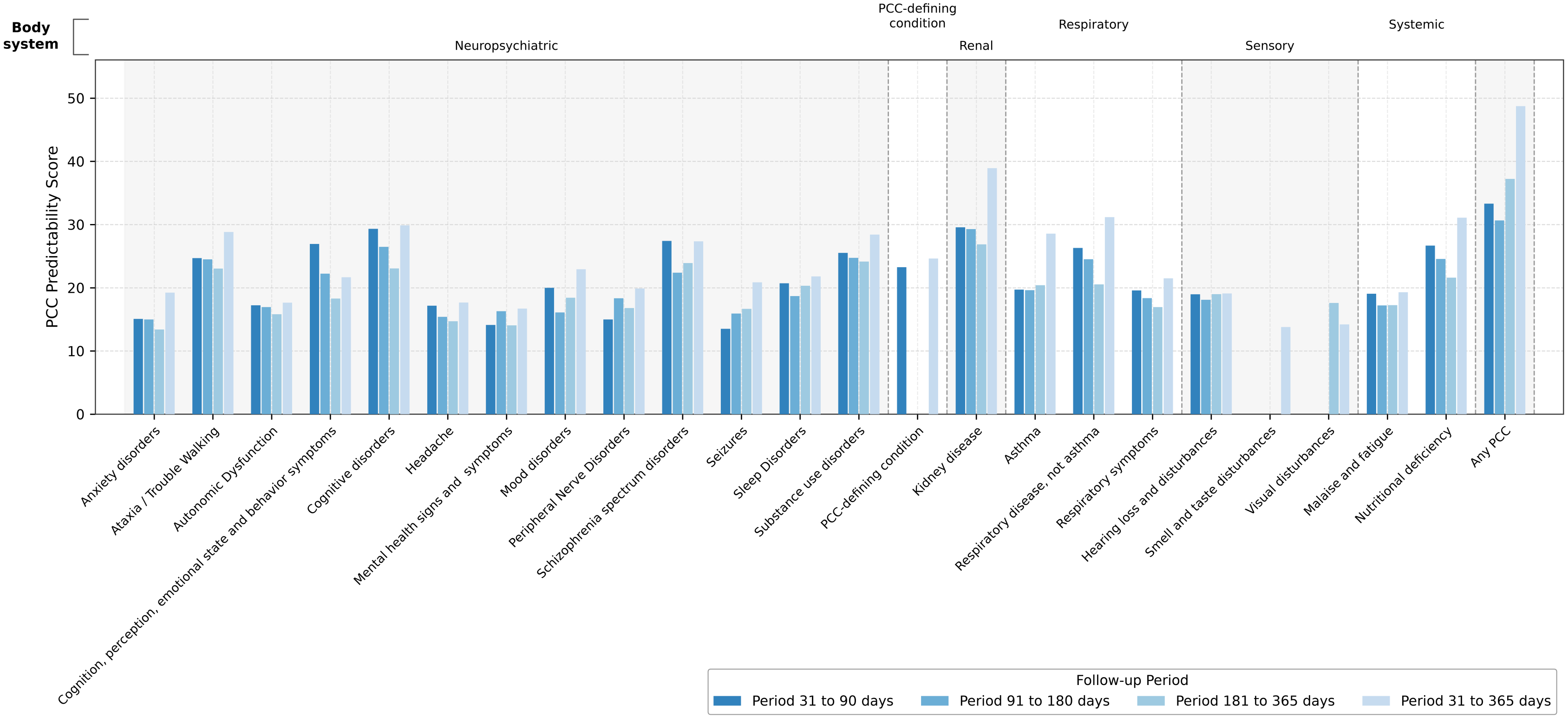


**Figure S6.** Predictability of post-COVID conditions across follow-up periods (part 2/2): Neuropsychiatric through the remaining body systems and Any PCC

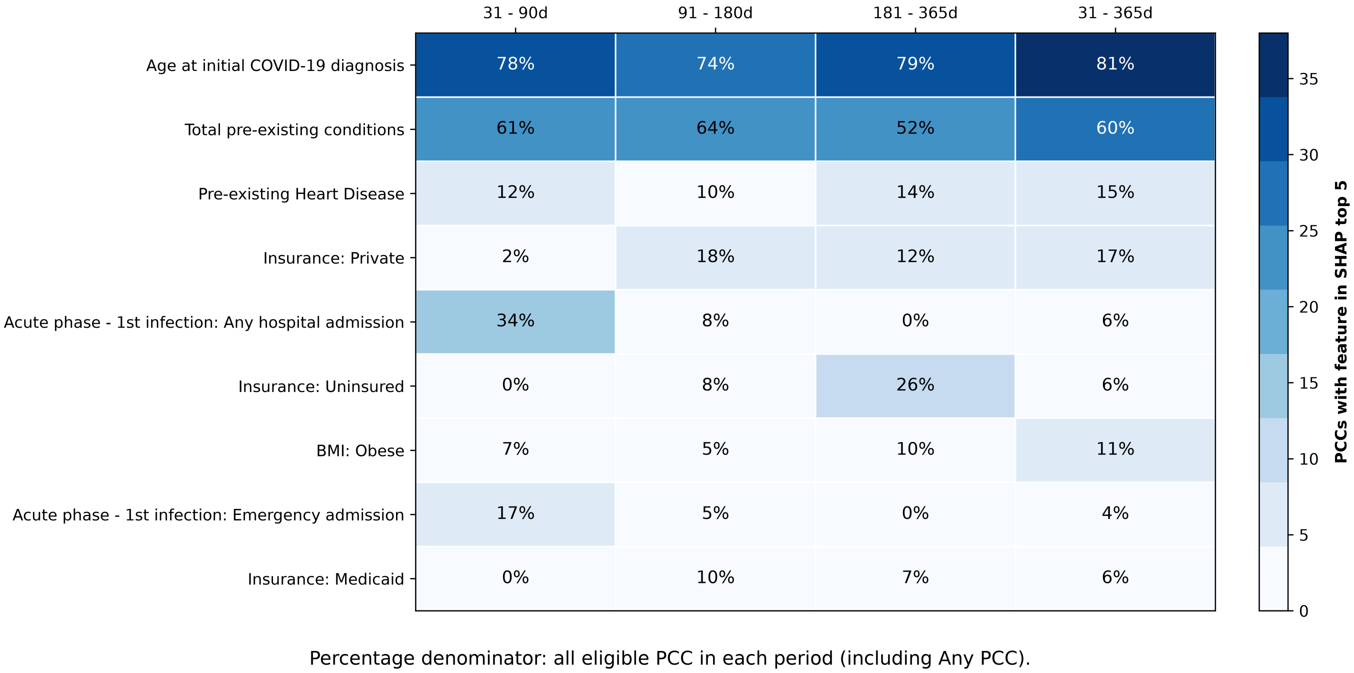



**Figure S7.** Features most frequently ranked among the top three predictors of post-COVID conditions based on absolute SHAP values

For each PCC-period model, the top five features were identified based on mean absolute SHAP values. The heatmap shows all features that were among the five most frequently selected in at least one period. Cell values indicate the percentage of eligible PCC models in each period, including Any PCC, that ranked each feature among their top five. Darker shading indicates more frequent selection.

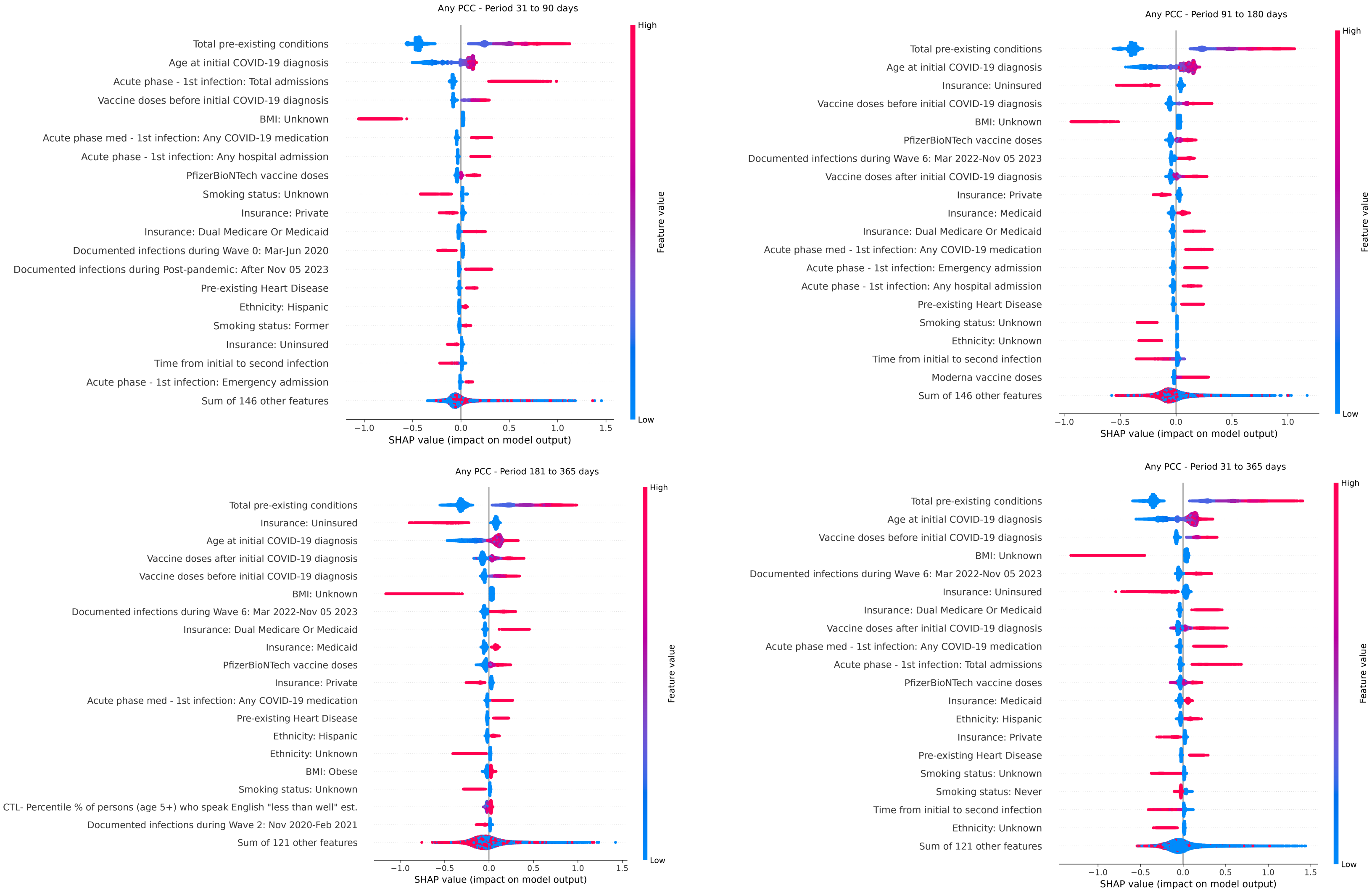



**Figure S8.** SHAP beeswarm plots for ‘Any PCC’ outcome

From left to right, top to bottom: Period 31-90 days, 91-180 days, 181-365 days, and aggregated 31-365 days.

Total pre-existing conditions and age at initial COVID-19 diagnosis were consistently ranked among the top three features across all periods. In the 31-90-day period, total admissions during the acute infection also appeared among the top three, suggesting that early overall PCC prediction captured acute clinical severity.

In the latter two periods, uninsured insurance status appeared among the top three but the SHAP values are negative when the feature’s value is high – indicating that uninured individuals are likely to not have any PCC. The aggregated 31-365-day period additionally prioritized vaccination before initial COVID-19 diagnosis over insurance status.
